# Usability and Acceptability of MAMAI, an AI-Enabled Maternal Health Support Prototype Among Frontline Health Workers in Nigeria: A Formative Mixed-Methods Evaluation

**DOI:** 10.64898/2026.12.17.26370751

**Authors:** Siyanai Zhou, Lauren Kotze, Milton Madanda, Carien Moolman, Paul Eloff, Salisu Bature, Mary Omozele Ohiowele, Modupe Olanrewaju, Khaleed Umar, Tahir Buhari, Kathleen Kehoe

**Affiliations:** Reach Digital Health, Cape Town, South Africa; eHealth Africa, 4-6 Independence Road, Kano, Nigeria; EHA Clinics, Kano and Abuja, Nigeria

**Keywords:** Frontline Workers, Artificial Intelligence, Maternal Health, Usability, Clinical Decision Support Systems

## Abstract

**Objective:** To evaluate the usability, acceptability, perceived clinical value, workflow fit and technical performance of MAMAI (Mothers and Midwives with AI), a hybrid online and offline, artificial intelligence (AI)-enabled maternal health support application for frontline health workers (FLWs) in Nigeria.

**Methods and analysis:** A formative mixed-methods study involving 92 FLWs (47 midwives or nurses, 43 community health extension workers, and two working in public health) in Kano (43) and Abuja (49), across 96 testing participations: one-to-one (35), group (50) and field testing (11). Data were collected using structured demographic and user experience surveys, and facilitator observations. Complementary technical assessment included 476 recorded task executions from user and internal testing, examining online AI response quality, offline frequently asked questions (FAQ) retrieval, processing times and resource use. Quantitative data were summarised using descriptive statistics, while qualitative observations were synthesised thematically to identify usability challenges, perceived clinic value, workflow fit and requirements for further development.

**Results:** Of the 92 FLWs, 86 (93%) rated their overall experience with MAMAI as good or excellent, and 89 (97%) indicated they would probably or definitely use the application. Most participants perceived MAMAI as useful in their work (88, 96%) and trusted its clinical guidance (87, 95%). Participants identified consultation preparation (66, 72%), patient-specific guidance (63, 68%) and referral support (43, 47%) as areas where MAMAI could assist their work. Qualitative findings reinforced these positive perceptions, highlighting the potential value of MAMAI for accessing clinical guidance and supporting maternal healthcare activities. However, facilitator observations revealed difficulties with navigation, patient record selection, and voice interactions. The companion paper reports language, voice, and modality findings. Online response demonstrated high automated answer relevance (median: 1.0) but lower faithfulness (median: 0.50), while offline FAQ retrieval was rapid (median 0.24 seconds). However, fallback recognition and online processing times require improvement.

**Conclusion:** MAMAI demonstrated promising perceived clinical value, but usability and technical limitations preclude routine deployment in its current form. The next phase should refine the prototype and validate clinical safety, independent task completion and workflow integration under realistic conditions; language and voice performance are addressed in the companion paper.

**What is already known on this topic:**

- Digital clinical decision support systems integrating AI have potential to strengthen healthcare provision in low-resource settings, but their implementation in these settings is often challenged by limited connectivity, usability barriers, and poor integration with existing clinical workflows.
- Evidence on the acceptability and usability of applications combining online generative AI with offline clinical guidance for frontline maternal healthcare remains limited.

**What this study adds:**

- Formative testing among 92 unique FLWs in Nigeria demonstrated high perceived usefulness (96%) and trust in MAMAI’s guidance (95%), despite observed challenges with navigation and patient record selection.
- Technical assessment demonstrated high online answer relevance and rapid offline retrieval, but identified limitations in offline fallback recognition and online latency, underscoring the gap between perceived usefulness and technical readiness.

**How this study might affect research practice or policy:**

- The findings identify priorities for developing and evaluating AI-enabled maternal health tools in resource-constrained settings, including clinically validated guidance, reliable offline functionality, intuitive interaction design and integration with existing care workflows before wider implementation.

## Introduction

Maternal mortality remains a major global health challenge, with the majority of the burden in sub-Saharan Africa (SSA) [1]. Nigeria accounted for approximately 29% of global maternal deaths in 2023, with the highest maternal mortality ratio of 993 deaths per 100,000 live births [1]. The 2024 Nigeria Demographic and Health Survey reported that approximately 43% of live births occurred in health facilities, with marked disparities between rural (29%) and urban (66%) areas [2]. Barriers to accessing maternal health identified by skilled birth attendants include household decision-making constraints, transportation difficulties, shortages of skilled health personnel and weak referral systems [3]. Despite these barriers in the resource-limited health system, frontline health workers (FLWs) play an important role in maternal health education, counselling, birth preparedness and referral [3,4].

Digital health interventions offer opportunities to support and strengthen maternal healthcare by facilitating FLW access to clinical information, supporting decision-making and improving service coordination [4,5]. A systematic review of mobile health interventions used by community health workers in SSA found evidence of increased facility-based deliveries. However, findings for antenatal care (ANC) utilisation were mixed [4, 6].

Recent advances in artificial intelligence (AI), particularly large language models (LLMs), offer opportunities for interactive and contextually relevant health information and decision support; however, this does introduce risks associated with inaccurate medical information [7]. Systematic reviews on clinical decision support systems in maternal healthcare have demonstrated potential benefits but also substantial variation in effectiveness, usability and implementation across settings [8,9]. Emerging evidence on generative AI in Nigeria found that LLM-assisted responses developed by FLWs received higher clinician ratings for completeness and empathy than responses produced without LLM assistance [10]. In Kenya, Obong’o and colleagues reported increasing utilisation of an electronic health record-integrated generative AI decision support system [11]. However, these evaluations leave important questions about the usability and acceptability of maternal health-specific AI prototypes that combine local-language voice and text interactions with online and offline functionality in resource-constrained settings [10,11]. The language, voice and modality findings from this testing are reported in a companion paper; this paper addresses usability, acceptability and technical performance.

Mothers and Midwives with AI (MAMAI) is an AI-enabled FLW support prototype developed to access health information and structured support for ANC, birth preparedness, danger sign recognition and urgent referral. This study aimed to evaluate the usability, acceptability and perceived usefulness of MAMAI among FLWs in Kano and Abuja in Nigeria. Specifically, we examined experiences of navigation, language and voice interactions, trust in guidance, and perceived fit within maternal healthcare workflows. We also explored experiences with online and offline functionality, identified barriers to use, and assessed requirements for prototype refinement. Complementary technical assessments of response quality, latency and offline information retrieval were used to contextualise user experiences. This formative evaluation was intended to inform further development rather than establish clinical effectiveness or improved maternal health outcomes.

## Materials and Methods

### Study design and setting

We conducted a formative mixed-methods evaluation of MAMAI, an AI-enabled maternal health support prototype, in Kano State and the Federal Capital Territory (FCT, Abuja), Nigeria, from September to October 2026. Guided by human-centred design principles [12], surveys, facilitator observations and participant feedback from individual and group testing examined overlapping dimensions of usability, acceptability, perceived usefulness, trust and workflow fit. FLWs tested the prototype’s online and offline functionality through simulated maternal healthcare scenarios during moderated individual and group sessions, and field testing in Tofa (Kano) and Kwali (Abuja). No patients participated. Technical assessment using telemetry data collected during internal testing and Kano user testing complemented these data. The evaluation aimed to inform prototype refinement rather than establish clinical effectiveness. Reporting was informed by the Good Reporting of a Mixed Methods Study (GRAMMS) criteria.

### MAMAI prototype and AI system

MAMAI is an AI-enabled Android application prototype designed to support FLWs, particularly community health extension workers (CHEWs) and midwives, in accessing maternal and newborn healthcare guidance. Its core functions include ANC consultation preparation (also referred to as the Copilot), patient-specific advice, structured Birth Preparedness Planning, counselling support, and behaviour-change audio stories in both English and Hausa (Figure 1). The application contains two key AI-enabled features: (1) *Ask MAMAI*, which allows participants to ask clinical questions and access contextualised guidance through patient-related workflows, and (2) a *Get Advice* feature, which provides contextualised guidance using simulated patient information, including gestational age, expected delivery date and clinical history. Clinical guidance for the knowledge base was grounded primarily in the Nigerian Standing Orders for Community Health Extension Workers [13], supplemented by population segmentation approaches (Pathways data [14]) and approved maternal health reference material including danger-sign frequently asked questions (FAQs) developed from Nigerian national ANC guidance.

**Figure 1.**
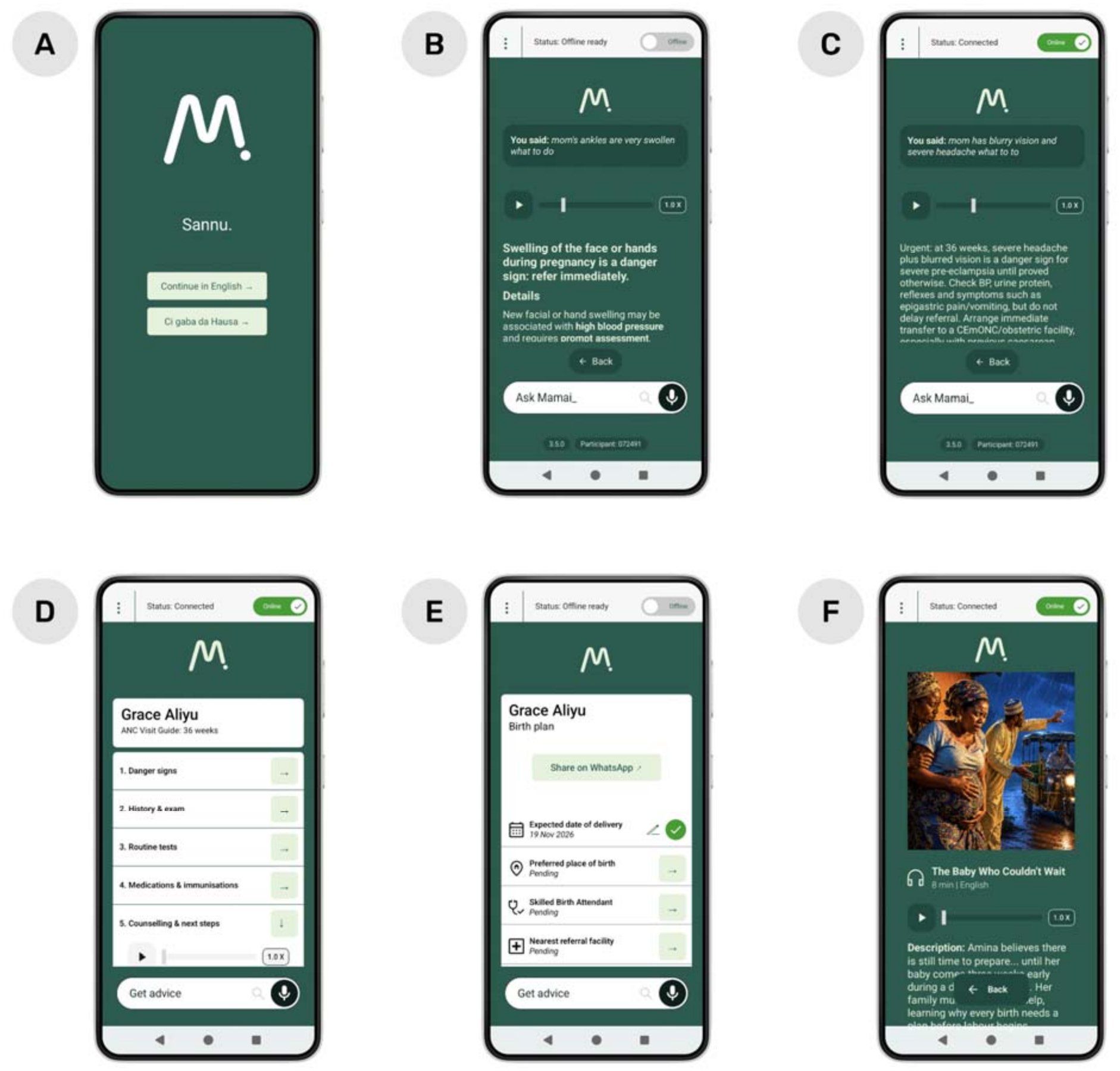
MAMAI Phase 1 prototype interface and core maternal health support functions. Panel A: Welcome screen illustrating the bilingual application supporting text and voice interactions; Panel B: offline retrieval of predefined clinical guidance; Panel C: online provision of contextualised guidance incorporating patient-specific information; Panel D: antenatal care (ANC) consultation support, including maternal danger-sign recognition; Panel E: structured Birth Preparedness Planning to support preparation for facility delivery and potential emergencies; and Panel F: behaviour-change audio stories designed to facilitate maternal health counselling and discussions with women and their families.

MAMAI supports Hausa and English text and voice interactions through distinct online and offline pathways (Figure 2). The offline voice functionality uses on-device speech recognition to transcribe spoken questions, then performs an embedding-based similarity search (*EmbeddingGemma* 300M ONNX model) against a locally stored FAQ knowledge base using cosine similarity. The system returns predefined clinical content, including text or prerecorded audio responses, rather than generating new medical advice. The offline architecture was deliberately limited to retrieval of predefined clinical responses following early technical assessments that identified limitations in the reliability and grounding of smaller, device-compatible language models. The online pathway uses cloud-based speech processing and LLMs to support more flexible, contextualised responses, with retrieval-augmented generation (RAG) approaches evaluated for grounding responses in clinical reference material. The system was designed to draw on an approved knowledge base, using RAG controls. For the online functionality, *ElevenLabs* was used for speech recognition and cloud-based language models (GPT-5.5 and GPT-5.6 Luna) for contextualised response generation.

**Figure 2.**
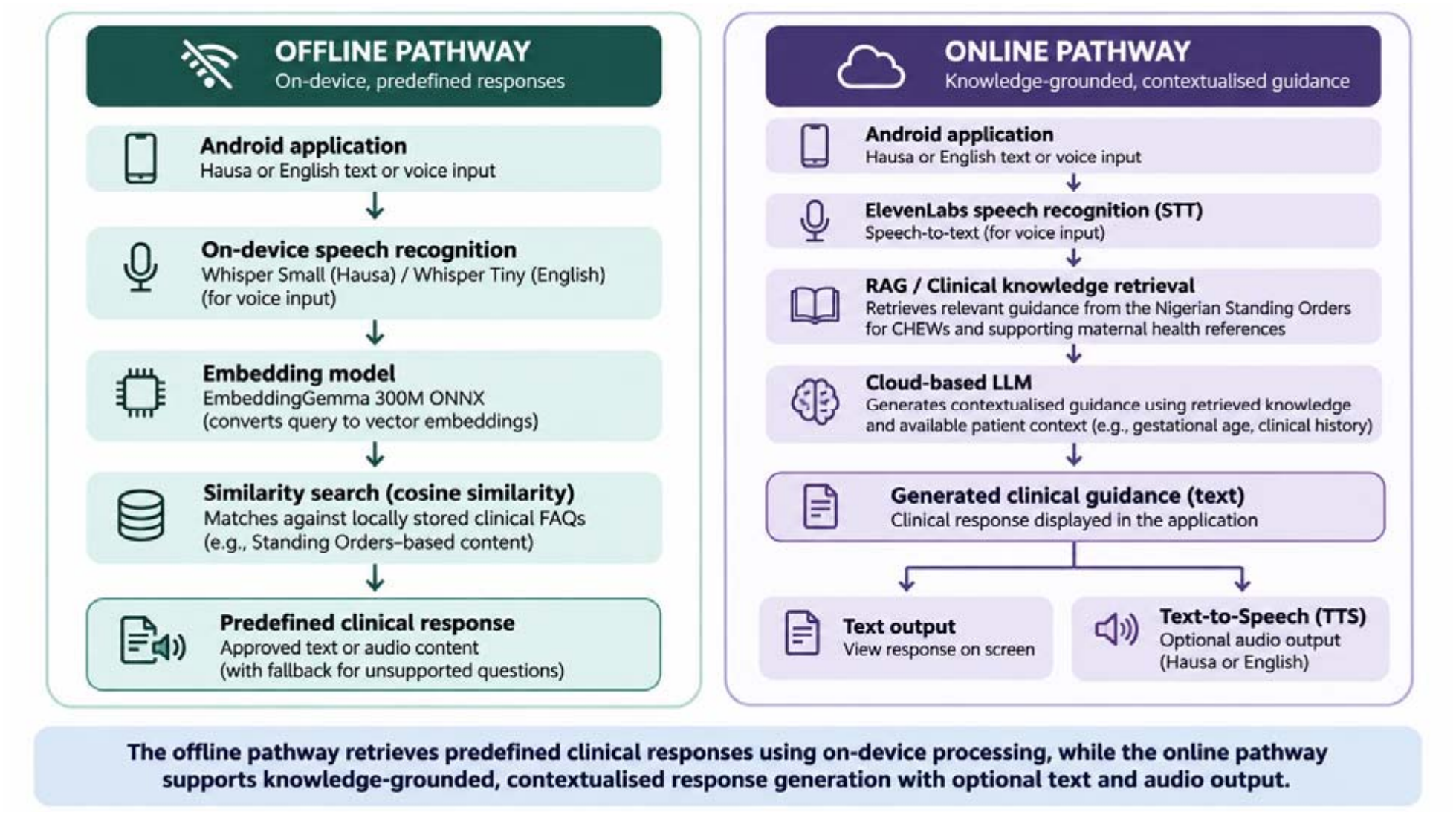
Online and offline processing architecture of the MAMAI prototype.

The system’s safety approach centered on constrained clinical content, predefined offline responses, fallback messages for unsupported questions and referral guidance for maternal danger signs. MAMAI was intended to supplement professional judgement, not provide autonomous diagnosis, prescribing, treatment or emergency management.

### AI performance assessment

#### Online response quality assessment

We assessed online response quality using 123 recorded interactions with the patient-specific *Ask MAMAI* function. As independently verified reference answers were unavailable, an automated LLM evaluator assessed three dimensions on a scale from 0 to 1: (i) *faithfulness*, reflecting the extent to which factual claims were supported by the supplied context; (ii) *answer relevance*, reflecting how directly and completely responses addressed the question; and (iii) *context precision*, reflecting the relevance of retrieved supporting information. Scores were summarised using medians and the proportion scoring at least 0.80 across each of the three measures. This threshold represented a descriptive indicator of relatively high scores rather than a validated clinical performance standard. Context precision was assessed only where retrieved contextual information was available.

#### Offline information retrieval assessment

Offline performance was evaluated using 80 recorded interactions, comprising 64 direct FAQ queries and 16 speech-based queries (10 English and six Hausa). The system’s retrieved FAQ identifier was compared with the predefined expected identifier. Where no relevant clinical FAQ was expected, a designated fallback response constituted the appropriate user-visible outcome. Performance was assessed separately using exact FAQ identifier matching and user-visible response correctness because different fallback identifiers could produce identical messages. Speech-based assessment measured FAQ retrieval following transcription, rather than independently verified speech recognition accuracy.

A supplementary offline benchmark evaluated 115 questions, including 55 originating from user testing and 60 generated using synthetic user profiles. Each question was assessed in four configurations: English text and voice, and Hausa text and voice. The primary outcome was the proportion of inputs retrieving the expected FAQ identifier, with additional assessment of whether the expected answer appeared among the three or five highest-ranked matches. The benchmark’s voice inputs were synthetically generated.

### Participants and user-testing procedures

#### Participants and recruitment

eHealth Africa (eHA) led purposive recruitment through eHA (37% FLWs recruited), government and Gates Foundation-supported facilities in Kano and Abuja. Eligible participants were aged 18 or older, actively involved in maternal, newborn, or community healthcare, able to provide informed consent, and had access to a personal or study-provided mobile device. FLW cadres included CHEWs, midwives, nurses and other relevant maternal health cadres.

#### User testing procedures

At both sites, trained facilitators conducted moderated individual, facilitated group and field testing. Following orientation, participants explored online and offline functions through simulated ANC preparation, Birth Preparedness Planning, urgent referral and counselling support, and a behaviour change audio story. Participants explored both text and voice functions. During individual testing, facilitators used a think-aloud approach, encouraging participants to navigate independently and documenting any assistance required, errors, confusion and responses to guidance. Group testing combined MAMAI exploration and scenario completion with facilitated discussions of usefulness, workflow fit and improvement priorities. Field testing assessed response speed, voice interaction and application stability under encountered device and network conditions. No patients were involved in any testing (Supporting Material SM1).

#### Data collection

Data collection comprised 35 individual, 50 group and 11 field testing participations, representing 92 unique FLWs. Four participants took part in both individual and group testing. In Kano, nine of the 20 individual testing participants had previously participated in formative interviews with the study team (7–12 September 2026) on existing care practices and information needs, during which no MAMAI application or prototype was shown. Demographic questionnaires preceded testing and user experience questionnaires followed it. Structured facilitator forms captured navigation, task-related observations and technical difficulties. Semi-structured post-test interviews and group discussions explored perceptions of clinical support, contextual barriers and design priorities (Supporting Material SM1).

### Analysis

Survey data were summarised using frequencies, percentages, medians and interquartile ranges (KK, SZ). Participant IDs were reconciled across testing activities to identify repeat participation. For the four participants who completed both individual and group testing, the initial individual survey was retained and the subsequent group survey excluded, yielding 92 unique participants for quantitative analysis. Group session facilitator observations were retained for qualitative synthesis, with prior prototype exposure acknowledged during interpretation.

Qualitative data from facilitator observations, post-testing interviews and group discussions were analysed in Microsoft Excel using framework-guided thematic analysis. Transcripts and qualitative data from facilitator observations, post-testing interviews and group discussions were coded by four researchers (KK, LK, CM, SZ), following thematic synthesis guided by the study objectives, with any discrepancies resolved through discussion and consensus.

Recurring and contrasting findings were organised around usability, perceived usefulness, trust, workflow integration, language and voice interactions, and improvement priorities. Individual participant observations and group-level feedback were analysed separately to preserve their respective units of analysis.

Online AI response-quality scores were summarised using descriptive statistics (PE, SZ). Offline retrieval performance was expressed as expected-response matching accuracy. For the supplementary benchmark, top-one, top-three and top-five accuracy were reported to assess whether the expected FAQ was ranked first or appeared among the three or five highest-ranked candidates. Telemetry latency was summarised using medians, interquartile ranges and observed ranges, while token consumption and Application Programming Interface (API) charges were aggregated by task (Table S4). Individual executions constituted the unit of technical analysis. For all technical telemetry operations recorded during the user testing week, available identifiers could not reliably distinguish the user testing and internal testing tasks; thus, analyses use pooled, operation-level data (Table S4).

Findings were integrated through narrative triangulation, comparing survey responses, qualitative feedback, facilitator observations and technical measurements to identify convergent findings, discrepancies and priorities for prototype refinement. Results were interpreted as formative evidence of usability and feasibility rather than clinical effectiveness.

### Ethics and involvement

The study was conducted in accordance with the Declaration of Helsinki. Ethics approval was obtained from the Kano State Ministry of Health Research Ethics Committee (SHREC/2026/8241; NHREC/17/03/2018; 2 September 2026) and the Federal Capital Territory Health Research Ethics Committee (FHREC/2026/01/470/02-09-26), with TB as principal investigator. Participation in this study was voluntary. Prototype testing involved simulated maternal healthcare scenarios rather than live patient care; thus, patients were not directly involved as research participants. Participants were informed that MAMAI was a prototype intended to support, not replace, professional clinical judgement. Participants were asked to remove the application from their phone after the user testing sessions.

## Results

### Assessment coverage and participant characteristics

The evaluation included 92 FLWs across Kano (43, 47%) and Abuja (49, 53%). Participants had a median age of 26 years (IQR: 23-30), and 82 (89%) were female. Most participants were midwives and nurses (51%) and CHEWs (47%). Over half worked in the government public sector (55%), and only 26% had over five years of maternal, newborn and child health experience. Participants represented urban (50%), peri-urban (27%) and rural (23%) settings (Table 1).

**Table 1.** Participant characteristics (n=92)

| **Characteristic** | **Category/statistic** | **Overall, n (%)** |
|---|---|---|
| Location | Kano | 43 (47%) |
|  | Abuja | 49 (53%) |
| Age (years) | Median [IQR] | 26 [23-30] |
| Gender | Female | 82 (89%) |
|  | Male | 8 (9%) |
|  | Unknown or Prefer not to say | 2 (2%) |
| Current role | CHEW or JCHEW | 43 (47%) |
|  | Midwife or nurse | 47 (51%) |
|  | Other | 2 (2%) |
| Employment | Government public sector | 51 (55%) |
|  | eHealth Africa | 34 (37%) |
|  | Implementing partner (Gates funded) | 7 (8%) |
| MNCH experience | Less than 1 year | 10 (11%) |
|  | 1–2 years | 30 (33%) |
|  | 3–5 years | 28 (30%) |
|  | 6–10 years | 12 (13%) |
|  | More than 10 years | 12 (13%) |
| Care setting | Health facility | 45 (49%) |
|  | Both facility and community | 37 (40%) |
|  | Community/household visits | 8 (9%) |
|  | General hospital | 1 (1%) |
|  | Outreach/mobile services | 1 (1%) |
| Area type | Urban | 46 (50%) |
|  | Peri-urban | 25 (27%) |
|  | Rural | 21 (23%) |

\*CHEW - Community Health Extension Worker; JCHEW-Junior Community Health Extension Worker; MNCH - maternal, newborn and child health; IQR - interquartile range

### Health worker experience, perceived clinical value and usability

#### Overall experience and acceptability

Of 92 participants, 86 (93%) rated their overall experience with MAMAI as good or excellent and 89 (97%) indicated that they would probably or definitely use the application if available. Most agreed or strongly agreed that MAMAI was easy to use (88, 96%), would be useful in their work (88, 96%) and would fit naturally into their routine activities (84, 91%) (Figure 3A). The majority of users (77, 84%) reported feeling comfortable using MAMAI with a pregnant woman or her family.

**Figure 3.**
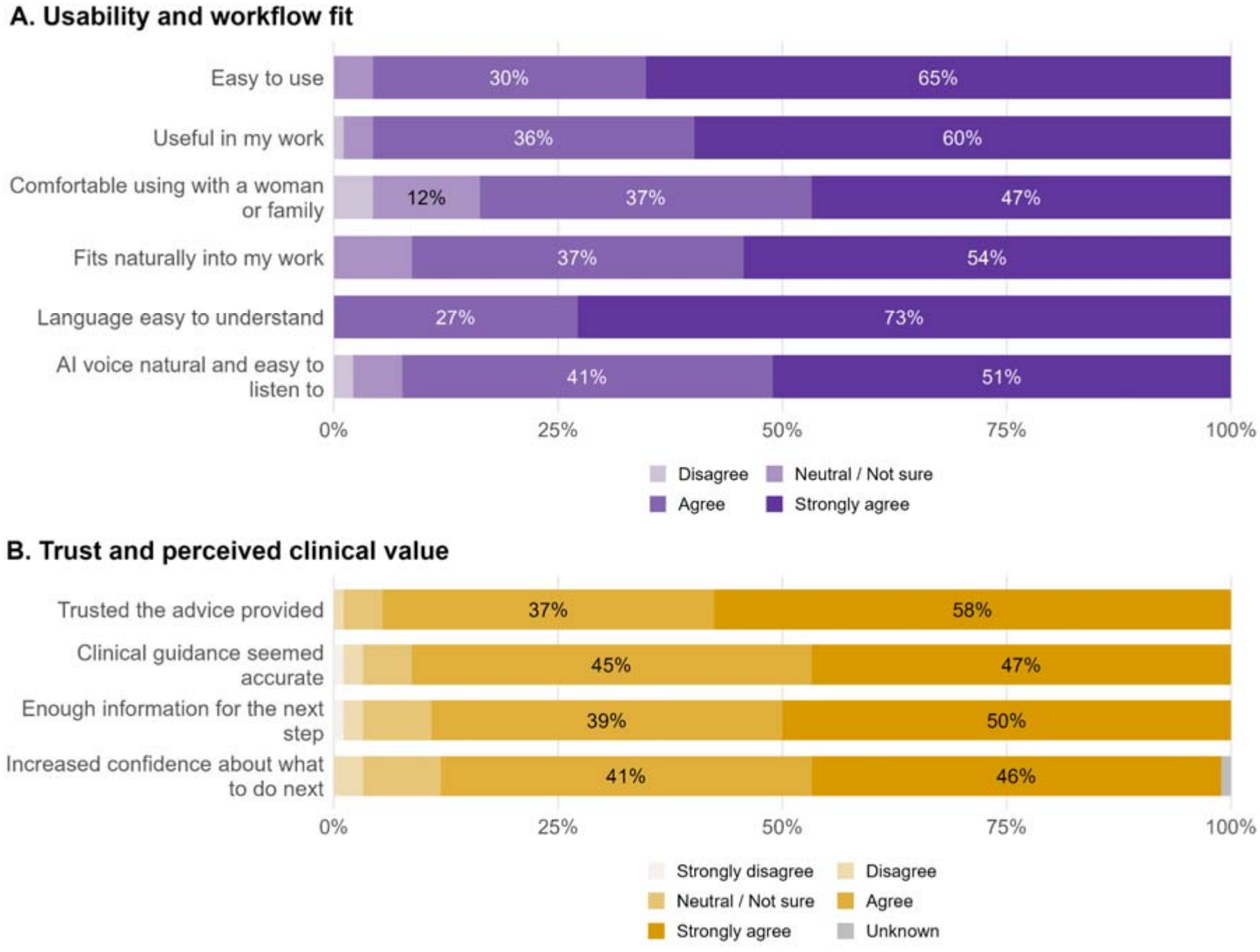
Health worker perceptions of MAMAI (n=92). (A) Perceived usability, workflow fit, language and voice experience. (B) Trust and perceived clinical value. Stacked bars show the distribution of survey responses. Unknown appears for users who chose to skip this question. Clinical accuracy and confidence measures represent participant perceptions rather than independently validated clinical outcomes.

#### Trust and perceived clinical value

Participants expressed considerable trust in MAMAI’s clinical guidance. Most agreed or strongly agreed that they trusted the advice provided (88, 96%) and considered the clinical guidance accurate (84, 91%) (Figure 3B). Similarly, 82 participants (89%) felt that MAMAI provided sufficient information to determine the next step, while 80 (87%) reported increased confidence in deciding what to do next. Group facilitator observations documented requests for more specific emergency management and counselling instructions, indicating a need for more actionable clinical guidance.

#### Perceived clinical usefulness

Before testing, participants most frequently identified referral coordination and follow-up (40, 43%), patient-specific decision support (38, 41%) and triage of urgent cases (37, 40%) as areas requiring additional support (Figure 4). After testing, consultation preparation emerged as the leading perceived application of MAMAI (66, 72%), compared with 20 participants (22%) who initially identified this as a support need. Patient-specific decision support (63, 68%) and guideline queries (38, 41%) were also selected more frequently after testing. In contrast, the proportions selecting referral coordination (43% before and 47% after) and triage (40% and 42%, respectively) were similar across both surveys. Overall, the perceived applications of MAMAI aligned with several existing support needs while extending to areas such as consultation preparation. One participant described the value of readily accessible clinical information:

*“This is very good. I could get information with no stress*.*”* Participant feedback, ABJ-OT-010, FCT, Midwife

**Figure 4.**
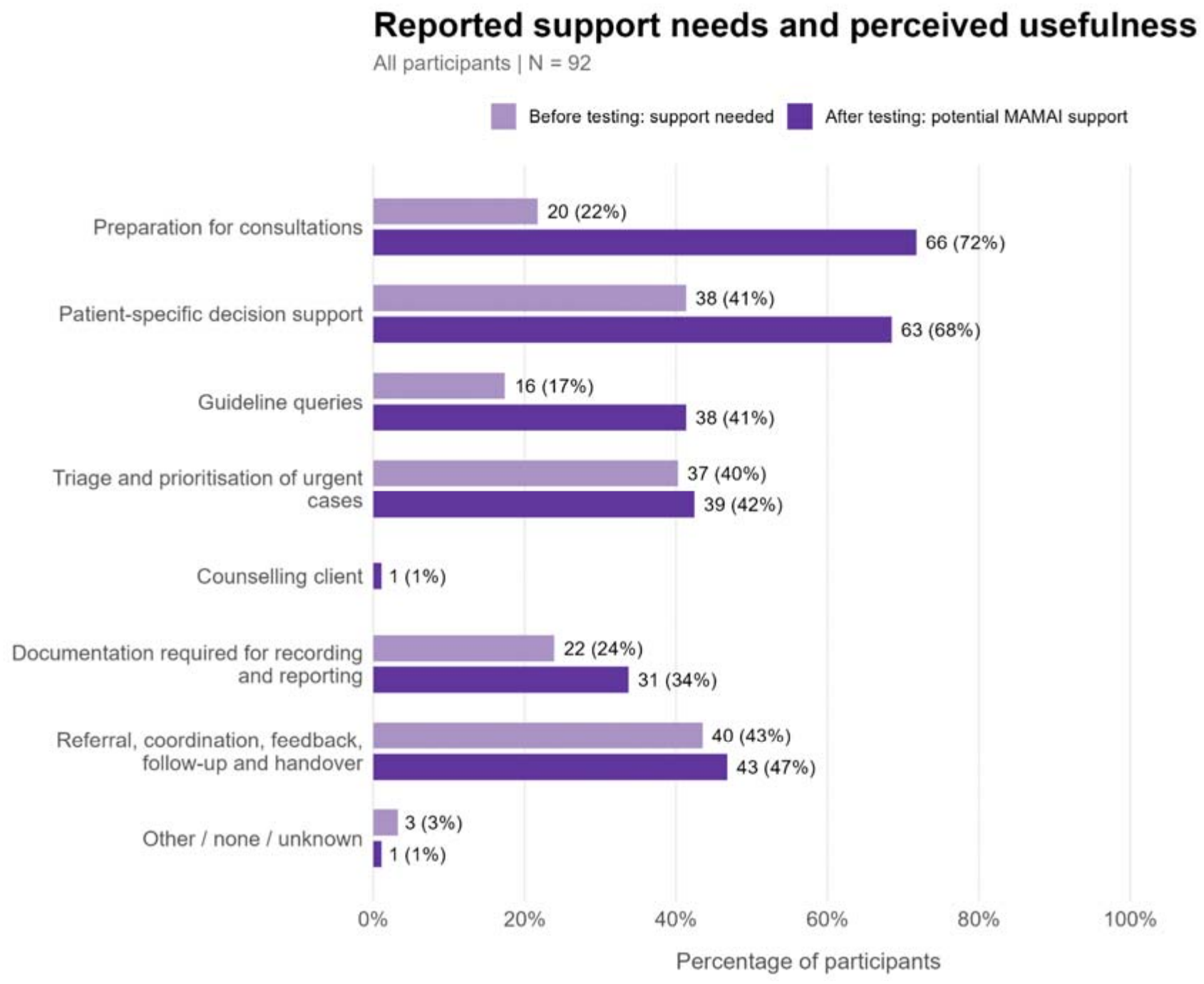
Reported support needs before testing and perceived usefulness of MAMAI after testing. Participants identified areas of their work requiring additional support before testing and areas where MAMAI could assist after testing (n=92). Multiple responses were permitted. Counselling was reported only in the post-testing survey. Differences reflect the alignment between existing support needs and perceived usefulness, rather than changes in support needs or demonstrated clinical effectiveness. Other/none/unknown includes free-text responses outside the predefined categories, explicit ‘none’ responses and missing answers.

#### Observed usability

Despite favourable ease of use ratings, facilitator observations revealed difficulties with independent navigation and task completion. Participants sometimes required assistance locating key functions, accessing Birth Preparedness Planning, distinguishing between general and patient-specific guidance, and navigating the online ANC guidance cards. During individual testing in the FCT one-to-one set (15), four participants (27%) used an incorrect or previously active patient record, including three whose task performance was rated as easy. One of these participants commented:

*“I like the app because it is easy*.*”* Participant, ABJ-OT-008, FCT, CHEW

These observations highlight that a positive user experience did not necessarily translate into correct and independent use of the application.

#### Language and voice experience

All participants (92, 100%) rated the application’s language as easy to understand, and 85 (92%) rated the AI voice as natural and easy to listen to. However, 18 (20%) identified unclear Hausa vocabulary as a difficulty (Figure S1). Facilitator observations also documented difficulties with speech recognition and recording controls. Detailed language, voice and modality findings, including analyses by site and cadre, are reported in the companion paper [15].

### Workflow fit, implementation barriers and user-identified needs

#### Care settings and workflow fit

Standing Orders or clinical guidelines (59, 64%) and consultation with other health workers or supervisors (52, 56%) were the most frequently reported sources of clinical information (Table S4). Participants most frequently anticipated using MAMAI at health facilities (54, 59%) or during home visits (28, 30%). Facility observations in Kano, however, documented different models of ANC delivery. Facility observations highlighted variations in ANC delivery, including team-based care arrangements in which multiple health workers shared responsibility for consultations and patient information was recorded in paper registers and women’s ANC cards. These arrangements raised practical considerations for shared access to patient information, continuity of guidance across health workers and integration with existing documentation practices to avoid duplication.

#### Continuity of care and actionable guidance

Participants identified needs extending beyond individual interactions with the application, including shareable Birth Preparedness Plans for women and families, access to previous questions and responses, and more comprehensive referral support. Although MAMAI provided counselling guidance for urgent referral scenarios, the tested functions did not support the wider referral process, including facility selection, information handover and follow-up. One group facilitator recorded:

*“MAMAI didn’t give exact counselling. Just asked them to counsel*.*”* (Facilitator observation - ABJ-GRP1, FCT)

Other facilitator observations documented requests for more specific emergency management instructions and clearer guidance on actions to take before referral.

#### Operational constraints

Of the 92 participants, 63 (68%) reported successfully downloading MAMAI, 15 (16%) were unable to download it, and 14 (15%) indicated that downloading was not applicable. Reported barriers included installation problems, limited device storage, device incompatibility and slow connectivity. Field testing documented varying network conditions and online response times, including instances of intermittent connectivity and unsuccessful loading of responses. Offline responses were consistently fast under the conditions tested. Facilitator observations also documented occasional application freezing or unresponsiveness during individual testing. These findings reflect limited prototype testing rather than sustained use in routine clinical settings.

#### Requirements identified through testing

Participants most frequently prioritised broader clinical content coverage (61, 66%), ease of use (35, 38%), and faster responses (34, 37%). Clinical guidance accuracy was the most frequently selected factor affecting future use (75, 81%), followed by ease of use (42, 46%), response speed (37, 40%) and fit with normal workflows (37, 40%). Together, facilitator and facility observations reinforced these priorities, highlighting needs for better workflow integration, continuity of patient information, actionable clinical and referral guidance, and reliable performance across devices and connectivity conditions. Further clinical validation, usability refinement and institutional engagement to assess readiness for routine use were identified as prerequisites for routine implementation (Table S6).

### AI response quality and technical performance

#### Online response quality

For 123 patient-screen Ask MAMAI interactions, automated answer relevance (median 1.0; 93% scoring ≥0.80) and context precision (median 0.80; 51% ≥0.80) were high, but faithfulness (median 0.50; 10% ≥0.80) was lower (Table 2A). Context precision was assessable in 113 interactions; ten lacked retrieved context. These scores indicate inconsistent documented grounding, not independently verified clinical errors or safety outcomes.

**Table 2.** Online response quality and offline FAQ retrieval performance.

| **A. Online Ask MAMAI: automated heuristic assessment** |  |  |  |
| **Metric** | **n** | **Median score** | **Score ≥0.80** |
|---|---|---|---|
| Answer relevance | 123 | 1.00 | 93% |
| Faithfulness | 123 | 0.50 | 10% |
| Context precision | 113 | 0.80 | 51% |
| **B. Offline FAQ retrieval: expected response and identifier matching** |  |  |  |
| **Assessment** | **n** | **Expected visible response, n (%)** | **Exact identifier match, n (%)** |
| Direct FAQ retrieval, overall | 64 | 40 (63%) | 26 (41%) |
| Specific clinical FAQ expected | 34 | 26 (77%) | — |
| Fallback response expected | 30 | 14 (47%) | — |
| English speech to FAQ retrieval | 10 | 8 (80%) | 5 (50%) |
| Hausa speech to FAQ retrieval | 6 | 3 (50%) | 0 (0%) |

\*Online heuristic scores range from 0 to 1; a score of at least 0.80 is a descriptive threshold, not a validated clinical performance standard. Expected visible response refers to the correct displayed FAQ or fallback message. Exact identifier matching requires the underlying FAQ identifier to match the expected identifier, even when different fallback identifiers display identical text. The specific FAQ and fallback rows are subsets of the 64 direct retrieval interactions. The evaluation did not include independent clinical adjudication of generated advice or reference-based assessment of speech transcription accuracy. Denominators represent recorded query executions, not unique participants; subgroup denominators vary by the expected response type.

#### Offline FAQ retrieval

Offline retrieval was assessed using 64 recorded direct query executions, rather than individual participants. Of these, 34 expected a specific FAQ, and 30 required a fallback response. The appropriate user-visible response was displayed in 40/64 (62.5%) executions, while 26/64 (40.6%) matched the exact FAQ identifier (Table 2B). Correct retrieval was higher for specific FAQs (26/34, 76.5%) than for fallback responses (14/30, 46.7%). Different fallback identifiers could produce identical user-visible responses. Repeated questions and limited clinical-topic coverage constrain interpretation.

#### Language and input modality

Among the 64 direct offline FAQ test queries, expected responses were displayed for 33/46 English (72%) and 7/18 Hausa (39%) direct queries, although the question sets differed. In the supplementary 115-question benchmark, exact FAQ matching was 58% for English versus 4% for Hausa voice (64% versus 19% for text). Voice inputs were synthetic, and performance reflected retrieval after transcription, not speech recognition accuracy. Hausa speech-based user testing included only six interactions, all expecting fallback. As reference transcripts were unavailable, word error rate could not be calculated, and real-world speech recognition accuracy was not independently assessed.

#### Latency and resource utilisation

Median processing time was 0.24 seconds for offline FAQ retrieval (64), compared with 119.62 seconds for five-card Copilot (maximum 449.44; 77) and 33.50 seconds for patient-screen Ask MAMAI (123). Cloud operations consumed 18.81 million tokens and incurred US$75.67 in metered charges; Copilot accounted for 82%. Offline operations had no recorded external AI API charges. These are operation-level measurements, not end-to-end consultation times or deployment costs.

## Discussion

### Principal findings

This formative mixed-methods evaluation demonstrated encouraging initial acceptability and perceived usefulness of MAMAI among FLWs in Kano and Abuja, Nigeria, alongside important usability and technical limitations. Participants particularly valued ANC consultation preparation, Birth Preparedness Planning and patient-specific clinical guidance. However, favourable usability ratings did not consistently correspond to independent or correct task completion, with some participants requiring assistance. Technical assessments showed high automated online answer relevance but weaker faithfulness and context precision, while offline FAQ retrieval was rapid but less reliable when fallback responses were expected. Hausa retrieval performed less well than English on non-equivalent question sets. Together, survey, observational and technical findings highlight a gap between perceived value and readiness for clinical use. MAMAI showed promise in addressing clinical information needs, but further usability improvements, technical refinements and independent clinical validation are needed before routine clinical implementation.

### Interpretation of performance and experience

The strong perceived value of MAMAI is consistent with evidence that digital clinical decision support can assist health workers in delivering maternity care. A systematic review of 47 maternity clinical decision support systems found generally favourable effects on care processes and outcomes, although substantial variation in intervention design, evaluation methods and implementation context limited generalisability [8]. In this study, participants particularly appreciated guidance from MAMAI that supported consultation preparation and translated patient information into practical next steps. Birth Preparedness Planning was also valued for structuring discussions about delivery and emergency preparation. This is particularly relevant in Nigeria, where inadequate birth preparedness can contribute to delays in accessing obstetric care. A recent study in Lagos found that only 26.6% of women were adequately prepared for childbirth and potential complications, with important gaps in transport arrangements, identification of delivery facilities and counselling [16]. MAMAI could therefore support FLWs in addressing these gaps through more structured and individualised birth preparedness counselling. These findings suggest that the potential contribution of MAMAI extends beyond information retrieval to supporting the organisation and application of clinical knowledge.

The discrepancy between perceived usability and observed task completion is particularly important. Despite favourable ease-of-use ratings, some participants required facilitator assistance, while others selected an incorrect patient record during scenario testing. These observations suggest that perceived usability may not adequately capture whether FLWs can independently access the appropriate guidance and apply it to the intended patient. This distinction is consistent with a systematic review of digital-health adoption among health workers in low- and middle-income countries, which identified perceived usefulness, trust and enabling conditions as important factors influencing acceptance and use [17]. For MAMAI, the relevant outcome is therefore not simply whether the application is considered easy to use, but whether priority clinical tasks can be completed correctly and independently.

A second important contrast concerns participants’ confidence in MAMAI’s guidance and its measured technical performance. Although participants generally perceived responses as trustworthy and clinically accurate, our automated LLM-based evaluation of online *Ask MAMAI* responses identified lower faithfulness and context precision than answer relevance. The offline system also had greater difficulty returning an appropriate fallback when no suitable predefined FAQ was expected. These automated measures assess response quality but cannot establish whether the advice was clinically correct or incorrect, as no independent clinical validation was undertaken. These findings nevertheless identify technical limitations that may not be apparent to users from the apparent relevance or plausibility of a response. WHO guidance on generative AI identifies inaccurate or incomplete outputs and automation bias as potential risks in healthcare, underscoring the need to distinguish perceived credibility from demonstrated clinical reliability [7].

The findings also highlight the relationship between accessibility and operational performance. Participants valued MAMAI’s voice and offline capabilities, but their experiences highlighted important limitations. Language and voice experience, including Hausa wording, speech input and the divergence between spoken and written language preferences, is analysed in the companion paper (yet to be published). Similarly, offline retrieval was fast but less reliable, whereas online responses offered richer guidance at the cost of longer processing times. These findings reinforce previous evidence that the practical value of mobile health technologies depends not only on their perceived usefulness, but also on their usability, technical reliability and compatibility with routine care [18].

### Implications for design and further implementation

The findings identify several priorities for prototype refinement. First, patient-specific functionality requires clearer identification of the active patient and more explicit differentiation between general and patient-specific guidance. Subsequent usability testing should assess correct patient selection, independent task completion and recovery from navigation errors, rather than relying primarily on perceived ease of use.

Second, Phase 2 should prioritise clinical response accuracy and safety for online routine antenatal questions, obstetric danger signs and urgent referral scenarios. Clinical reviewers should assess incorrect advice, missed danger signs and inappropriate referral recommendations. Offline testing should assess retrieval of known FAQs and appropriate fallback responses when no suitable answer exists. Hausa and English speech recognition should be tested using naturally spoken questions reflecting site-specific accents, in quiet and noisy environments. Testing should distinguish transcription errors from incorrect FAQ retrieval to identify the source of incorrect responses and guide targeted improvements.

Third, operational refinements should address response latency, loading feedback, device compatibility and flexible text, voice, online and offline interaction. The substantial processing time and metered charges associated with Copilot suggest that optimisation should be assessed alongside response quality rather than as a separate engineering objective. Future evaluations should measure complete user-visible interaction times under realistic connectivity and device conditions.

Finally, subsequent phases should assess whether MAMAI fits into routine clinical workflows. Facility observations showed that ANC may involve several health workers and paper records. Participants also requested access to previous guidance, shareable birth plans and better referral support. Further testing should determine how MAMAI can support these activities without duplicating documentation or increasing workload. This aligns with WHO guidance on integrating digital interventions into existing health systems [5].

### Strengths and limitations

A strength of this study was the integration of surveys, facilitator observations, participant feedback and technical telemetry across two Nigerian settings. Individual, group and field testing provided complementary evidence, revealing usability difficulties not consistently reflected in favourable survey responses.

However, findings should be interpreted within the scope of a formative evaluation. Participants were purposively recruited and were not representative of all FLWs in Nigeria. Thirty-four participants (37%) were eHealth Africa employees, which may have raised acceptability ratings. Four participants had prior exposure to MAMAI before group testing, which may have influenced their contributions to group discussions, although their repeat survey responses were excluded from quantitative analysis. Most testing involved simulated scenarios, including patient-specific functions using simulated records, and brief prototype exposure. Group-level observations could not always be linked to individual survey responses, limiting direct triangulation. Findings therefore reflect high initial perceived acceptability, not sustained use in routine care.

The technical findings have similar constraints. Offline retrieval was assessed using a limited set of clinical questions, some of which were repeated. The supplementary benchmark included synthetic inputs, limiting its relevance to naturally occurring clinical interactions. Importantly, automated response-quality scores and expected FAQ matches were not independently validated against clinical reference standards. The study therefore cannot establish the clinical accuracy or safety of MAMAI’s guidance. Nor can it determine whether the application improves clinical practice or maternal and newborn health outcomes. We were not able to distinguish internal from FLW testing interaction (although the latter formed the majority), which limits the interpretation and generalisability of technical findings.

## Conclusion

MAMAI demonstrated promising initial acceptability and perceived clinical value among FLWs in Nigeria, particularly for ANC consultation preparation, Birth Preparedness Planning and patient-specific guidance. However, observed usability difficulties, limitations in AI response grounding, inconsistent offline retrieval and variable technical performance highlight important barriers to routine implementation. This formative evaluation contributes evidence on both the potential value and practical constraints of hybrid AI-supported maternal healthcare tools. The next phase should prioritise clinical validation, safe and reliable interaction, and evaluation of independent use within routine care workflows.

## Acknowledgements

We thank the leadership at Reach Digital Health and eHealth Africa for their collaboration and support. We especially acknowledge the 92 frontline health workers who participated in this study and the EHA Clinics facility teams in Kano and the Federal Capital Territory; CLEAR Global for the Hausa translation and the offline speech model; and ACE Strategies for session filming. We also thank the technical team at Reach Digital Health for providing access to the system data. Finally, we thank the facility staff and the facilitators: Tahir Buhari, Salisu Bature and Modupe Olanrewaju in Kano, and Dr Khaleed Umar in Abuja.

## Contributors

KK, SZ, MM and TB conceptualised the study. CM and LK were involved in prototype design and development. PE conducted the technical assessment of MAMAI. SZ, KK, TB, and LK developed the methodology. SB, MOO, KU, and MO collected data. KK and SZ performed data analysis. SZ drafted the original manuscript. All authors contributed to the review and editing. MM supervised the project.

## Funding

This research, including prototype development and testing, was funded by the Bill and Melinda Gates Foundation (MAMAI Phase 1, grant number INV-103675). The evaluation was conducted in partnership with eHealth Africa (eHA) and EHA Clinics. The funders had no role in study design, data collection and analysis, the decision to publish or preparation of the manuscript.

## Competing interests

KK, LK, MM, CM, PE and SZ are employed by Reach Digital Health, which developed the MAMAI prototype. TB, SB, MOO, MO, and KA are employed by eHealth Africa or EHA Clinics, which partnered in implementing the study. OpenAI, a provider of the large language model technology used by MAMAI, previously provided Reach Digital Health with in-kind cloud computing credits through an unrelated project. These credits were awarded before MAMAI was conceptualised and were subsequently used to support prototype testing. OpenAI had no role in the study’s design, implementation, analysis or reporting. No author reports a personal financial interest in the technologies evaluated.

## Patient and public involvement

Patients and/or the public were not involved in the design, conduct, reporting, or dissemination plans of this research.

## Patient consent for publication

Not applicable.

## Data availability statement

Aggregate data relevant to the study are included in the article or its online supplemental materials. De-identified survey data are available on reasonable request from the EHA Group Research Committee, subject to the data-sharing agreement between eHealth Africa, EHA Clinics and Reach Digital Health. Public deposition is not possible because participant consent did not cover unrestricted data sharing. Facilitator observation notes and session recordings cannot be shared because the consent and the ethics approvals restrict them to the study team.

## Notes

### Author Declarations

The study was conducted in accordance with the Declaration of Helsinki. Ethics approval was obtained from the Kano State Ministry of Health Health Research Ethics Committee (SHREC/2026/8241; NHREC/17/03/2018; 2 September 2026) and the Federal Capital Territory Health Research Ethics Committee (FHREC/2026/01/470/02-09-26), with TB as principal investigator. Participation in this study was voluntary. Prototype testing involved simulated maternal healthcare scenarios rather than live patient care; thus, patients were not directly involved as research participants. Participants were informed that MAMAI was a prototype intended to support, not replace, professional clinical judgement. Participants were asked to remove the application from their phone after the user testing sessions.

