## Supplementary Material for "Usability and Acceptability of MAMAI, an AI-Enabled Maternal Health Support Prototype Among Frontline Health Workers in Nigeria: A Formative Mixed-Methods Evaluation"

### **Supporting Material**

#### **SM1: Frontline Health Worker User Testing Procedures**

**Overview**

MAMAI Phase 1 user testing comprised three complementary activities: moderated individual testing, facilitated group testing and technical field testing. Activities took place in Kano State and the Federal Capital Territory (Abuja), Nigeria, between September and October 2026.

Structured procedures developed for the Phase 1 evaluation guided testing. Individual testing focused on usability, perceived clinical usefulness and interactions with the prototype. Group testing combined individual application exploration with facilitated discussion of usability and potential workflow integration. Field testing examined application functionality under the device and connectivity conditions encountered at the testing locations. All activities involved an early Android application prototype and simulated maternal healthcare scenarios rather than clinical use with actual patients.

**Table S1.** Documented user-testing activities by site

| **Testing activity** | **Kano State** | **Abuja (FCT)** |
| --- | --- | --- |
| One-to-one testing | 20 participants | 15 participants |
| Group testing | 20 participants (four session sheets) | 30 participants (two session sheets and two summary forms) |
| Field testing | Six participants in Tofa | Five participants in Kwali |

*Counts represent testing participations. Four participants completed both individual and group testing (three in Kano and one in Abuja). The quantitative sample therefore comprised 92 unique FLWs.

**One-to-one testing**

*Purpose and format*

Moderated one-to-one sessions examined how frontline health workers navigated MAMAI, located clinical support functions, interpreted its responses and considered its usefulness within routine maternal healthcare. The facilitator guide allocated approximately 90–120 minutes per session.

*Session procedure*

1. Introduction and baseline questionnaire. The facilitator introduced the study and prototype, followed the consent procedure and administered a demographic questionnaire covering professional role, clinical experience, language preferences, device access and connectivity. The guide required separate confirmation of consent before audio or video recording.
2. Independent exploration. Participants were invited to explore MAMAI independently for approximately five minutes before undertaking the structured tasks. Facilitators observed initial navigation, feature discovery and participants' expectations without directing them towards specific functions.
3. Scenario-based testing. Participants were presented with four simulated maternal healthcare scenarios (Table S2). Facilitators used a think-aloud approach, encouraging participants to describe what they were attempting, expecting and finding confusing. Participants controlled the application themselves. Facilitators were instructed to assist only when necessary to continue and to document any assistance given.
4. Post-testing questionnaire and interview. The guide specified completion of a user experience questionnaire followed by a semi-structured interview. Questions explored perceived usefulness, ease of use, trust in clinical guidance, relevance to work routines, language and voice interactions, and suggested improvements.

*Observation and documentation*

Structured facilitator forms were used to document navigation difficulties, hesitation, assistance required, comprehension of responses, voice and audio experiences, technical problems and relevant participant comments. Observations were recorded using participant identifiers.

**Group testing**

*Purpose and format*

Group testing examined participants' individual interactions with MAMAI alongside their collective reflections on its usefulness, acceptability and potential integration into maternal healthcare workflows. The facilitator guide proposed sessions involving approximately five to six participants, lasting 90–120 minutes.

*Session procedure*

1. Orientation and baseline assessment. Facilitators introduced the study, followed the consent procedure and administered individual demographic questionnaires.
2. Independent application exploration and scenario testing. Participants explored MAMAI using their own or study-provided devices and attempted the clinical scenarios in Table S2. The facilitator guide instructed participants to work independently rather than collaborate or copy another participant's actions. Facilitators observed interactions and used brief, individual think-aloud prompts where practical.
3. Facilitated group discussions. Following task exploration, participants discussed their experiences with navigation, clinical guidance, language, voice interactions, workflow fit and potential improvements. Facilitators were instructed to encourage different perspectives and provide opportunities for all participants to contribute.
4. Individual user experience questionnaire. Participants completed the questionnaire independently, rather than providing a collective group response.

*Observation and documentation*

Facilitators recorded usability concerns, technical difficulties, participant feedback and discussion themes in group-level observation forms. These forms were treated as evidence of group experiences rather than individual task-completion records.

**Standardised clinical scenarios**

The individual and group facilitator guides specified four core scenarios covering antenatal care, birth preparedness, urgent referral and community education.

**Table S2**. Core scenarios and corresponding MAMAI functions

| **Scenario** | **Simulated situation** | **Intended application interaction** |
| --- | --- | --- |
| 1. Antenatal care preparation | A woman at 30 weeks' gestation attends her first ANC visit after missing earlier appointments. | Locate the simulated patient and access ANC guidance in offline mode, then repeat the task online. |
| 2. Birth Preparedness Planning | A woman at 36 weeks' gestation intends to deliver at home. The group-testing script additionally describes a previous negative facility experience. | Complete the patient's Birth Preparedness Plan and explore relevant counselling support in online mode. |
| 3. Urgent referral and counselling | A woman at 26 weeks' gestation reports severe headache and blurred vision, while family members propose delaying referral. | Access patient-specific guidance to support urgent referral counselling using online functionality. |
| 4. Community education | A frontline health worker prepares for a community outreach session promoting facility-based delivery. | Locate and listen to a behaviour-change audio story using offline functionality, then consider its potential use during community education. |

*The scenarios used fictitious patient information. Facilitators were instructed not to provide clinical answers during task completion. The prescribed testing modes differed by scenario. ANC preparation involved both offline and online testing; Birth Preparedness Planning and urgent referral support used online functions, and the audio-story scenario used offline functionality.

**Technical field testing**

*Purpose and setting*

Technical field testing examined application functionality under the conditions encountered in Tofa, Kano State, and Kwali, Abuja. Unlike the moderated individual and group sessions, field testing primarily focused on device compatibility, connectivity, response speed, speech recognition, audio playback and application stability.

*Testing procedure*

The field-testing guide specified the following activities:

1. Orientation and baseline assessment. Facilitators introduced the study, followed the consent procedure and administered individual demographic questionnaires.
2. Application interaction. Participants attempted assigned tasks using online and offline functions where applicable. Facilitators observed whether the intended functions could be accessed and whether responses were returned.
3. Technical observation. Facilitators documented connectivity, response speed, speech recognition, audio playback, response availability, application freezing or crashes, and difficulties completing the assigned tasks.
4. User feedback**.** Following testing, participants were asked whether MAMAI responded sufficiently quickly, whether anything failed or behaved unexpectedly, and whether the prototype could be used in their usual working environments.
5. Recording of findings**.** Structured technical observation forms captured device and application performance. Where response times were recorded manually, we distinguished these measurements from instrumented application telemetry.

*Site-specific implementation*

In Tofa, testing included online and offline functionality, Hausa speech recognition, audio playback, system reliability and device compatibility. Connectivity at the field site was generally strong, limiting assessment under severely constrained network conditions. In Kwali, five Android devices were tested, with facilitators documenting online and offline response times, network conditions, voice functionality and application stability. In Kwali, connectivity was stable but intermittent, with no complete network blackout. Consequently, field testing provided evidence of prototype functionality under the conditions encountered at these locations, rather than a controlled assessment across all possible connectivity environments.

**Data collection across testing activities**

**Table S3**: Three testing activities and their complementary form of evidence.

| **Evidence source** | **Individual testing** | **Group testing** | **Field testing** |
| --- | --- | --- | --- |
| Demographic questionnaire | Individual responses | Individual responses | Individual responses |
| User experience questionnaire | Individual responses | Individual responses | Individual responses |
| Facilitator observations | Individual navigation and task experiences; participant comments | Group-level observations, with individual details where recorded; participant comments | Technical and functional observations; participant comments |

*The different observation formats were retained as distinct evidence sources. The field observation measurements were also distinguished from the separate instrumented application telemetry assessment described in the main manuscript.

#### **SM2: MAMAI functions and technical tasks**

**Table S4:** MAMAI functions and technical tasks evaluated, by online and offline processing mode.

| **Online** | | **Offline** | |
| --- | --- | --- | --- |
| **Task** | **n** | **Task** | **n** |
| Copilot (5 cards) | 77 | FAQ retrieval | 64 |
| Non-facility birth barrier messaging | 27 | ASR (Hausa) | 6 |
| Patient and birth plan data | - | ASR (English) | 10 |
| Patient profile | - |  |  |
| Birth plan barriers | 79 |  |  |
| App-side tracing of AAQ voice recording | 89 |  |  |
| Ask MAMAI (Patient screen) | 123 |  |  |
| Ask MAMAI (Home screen) | 1 |  |  |
| **Total** | **396** |  | **80** |

*The 476 records comprise 307 OpenAI-model-backed task executions, 80 local offline operations and 89 app-side remote voice-tracing entries.

#### **SM3: Health workers’ perceptions**

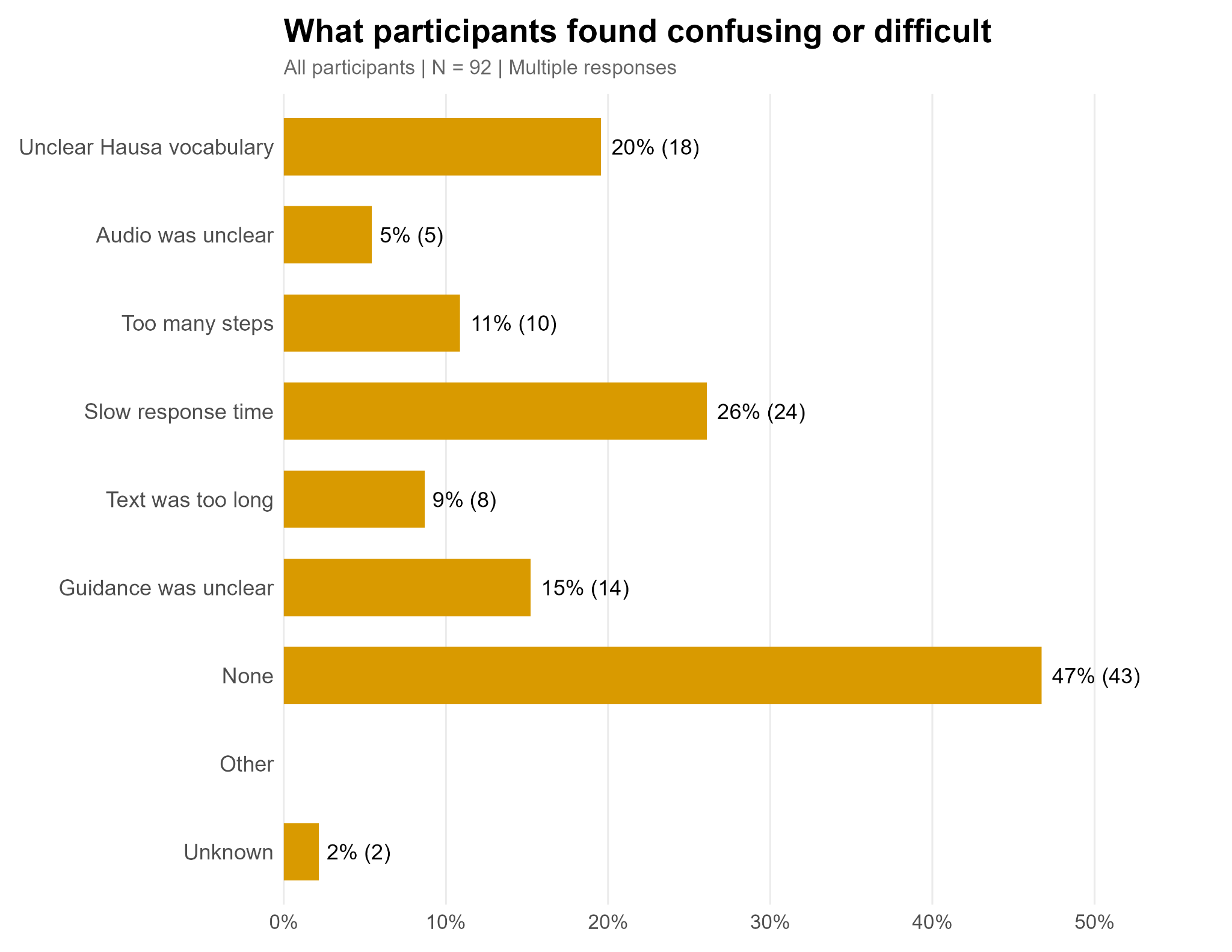

**Figure S1.** Health workers’ perceptions of MAMAI response, language and audio quality (n=92). Difficulties identified by participants during user testing, presented as counts and percentages. All percentages use the full sample as the denominator.

#### **SM4: Workflow, barriers and needs**

**Table S5. Reported clinical information sources, anticipated use, download outcomes and implementation priorities among frontline health workers (n=92)**

| **Domain** | **Indicator** | **n (%)** |
| --- | --- | --- |
| **Sources of clinical information** | Standing Orders or clinical guidelines | 59 (64) |
|  | Other health workers or supervisors | 52 (56) |
| **Anticipated settings for MAMAI use** | Health facilities | 54 (59) |
|  | Home visits | 28 (30) |
| **Application download outcomes** | Successfully downloaded | 63 (68) |
|  | Unable to download | 15 (16) |
|  | Not applicable | 14 (15) |
| **Priorities for improving MAMAI** | Broader clinical content coverage | 61 (66) |
|  | Easier to use | 35 (38) |
|  | Faster responses | 34 (37) |
| **Factors influencing future use** | Accuracy of clinical guidance | 75 (81) |
|  | Ease of use | 42 (46) |
|  | Response speed | 37 (40) |
|  | Fit with normal workflows | 37 (40) |

*Values are frequencies and percentages of the 92 unique participants. Four repeat group survey records were excluded, retaining each participant's initial individual testing record. Questions on clinical information sources, anticipated use settings, improvement priorities and factors influencing future use permitted multiple responses; percentages within these sections therefore do not necessarily sum to 100%. Download outcomes were mutually exclusive. Anticipated use reflects participant expectations rather than observed routine implementation.

#### **SM5: Refinement priorities**

**Table S6.** Implementation requirements identified through participant feedback and observations

| **Domain** | **Evidence from testing** | **Identified requirement** |
| --- | --- | --- |
| Integration into clinical workflows | Facility observation of team-based ANC care and paper documentation | Shared access to patient information and avoidance of duplicate recording |
| Continuity of care | Participant requests for shareable birth plans and previous responses | Persistence and sharing of information beyond individual interactions |
| Referral and clinical guidance | Group feedback on insufficiently specific counselling and referral guidance | More actionable guidance and assessment of referral coordination needs |
| Technical reliability | Installation difficulties, intermittent connectivity, loading failures and device freezes | Reliable operation across devices and connectivity conditions |
| Readiness for routine use | Survey priorities concerning content accuracy, coverage, speed, usability and programme approval | Further clinical validation, usability refinement and institutional engagement |

*Survey percentages are based on n=92, and questions about improvement priorities and future use permitted multiple responses. Implementation requirements include both participant requests and considerations arising from observations; they are not validated implementation outcomes.
